# AI Chatbot Use for Emotional Support and Mental Health Symptoms Among US Young Adults

**DOI:** 10.64898/2026.12.13.26370343

**Authors:** Emily E. Haroz, Roy Adams, Elizabeth A. Stuart

## Abstract

**Background:** Earlier US estimates of artificial intelligence (AI) chatbot use for mental health support among young adults came from a subsample of 147 respondents and from a nonprobability online panel.

**Methods:** We analyzed the public-use file from Round 8 of the National Center for Health Statistics Rapid Surveys System, fielded February 26 to March 23, 2026, in two probability-based online panels. The sample was 706 respondents ages 18 to 24. We estimated weighted prevalence and adjusted prevalence ratios (APRs) from survey-weighted log-link regression models, with respondents who had never used a chatbot as the reference group.

**Results:** Of 700 respondents with classified chatbot use, 46.6% (95% CI, 41.9%-51.4%) had ever used an AI chatbot or companion and 8.8% (95% CI, 6.5%-11.4%) had used one for emotional support, an estimated 2.8 million young adults. Compared with never users, emotional support users had higher prevalence of depressive symptoms (APR, 1.92; 95% CI, 1.01-3.67), anxiety symptoms (APR, 2.32; 95% CI, 1.24-4.31), frequent loneliness (APR, 2.41; 95% CI, 1.41-4.11), and past-12-month suicidal thoughts, a plan, or an attempt (APR, 2.20; 95% CI, 1.03-4.71). Of 338 chatbot users who answered, 7.6% (95% CI, 4.7%-11.6%) reported advice that felt emotionally harmful. After additional adjustment for past-year counseling or therapy, confidence intervals continued to exclude one for anxiety and loneliness.

**Conclusions:** In primary models, young adults who had used an AI chatbot for emotional support had about twice the prevalence of depressive symptoms, anxiety symptoms, frequent loneliness, and suicidal thoughts or behaviors of young adults who had never used a chatbot. The survey is cross-sectional and measured lifetime chatbot use, and the direction of the association cannot be determined.

## Introduction

Young adults use artificial intelligence (AI) chatbots at higher rates than other age groups.^1^ In a 2025 probability-based survey of 147 US respondents ages 18 to 21, 22.2% had used AI for advice or help when feeling sad, angry, or nervous.^2^ In a 2026 online panel of 1,500 US adults ages 18 to 24, 34.1% reported lifetime chatbot use for mental health support, with past-30-day use associated with higher levels of depressive and anxiety symptoms compared to no past-30-day use.^3^ We used a National Center for Health Statistics (NCHS) survey that recruits a random sample of households to examine associations of AI chatbot use with mental health symptoms, loneliness, and suicidal thoughts and behaviors among adults ages 18 to 24.

## Methods

We analyzed the public-use file from Round 8 of the NCHS Rapid Surveys System, fielded February 26 to March 23, 2026, with 8,026 US adults from two probability-based online panels.^4^ Of invited panel members, 64.0% completed the survey.^4^ We included 706 respondents ages 18–24. Johns Hopkins Bloomberg School of Public Health determined the analysis non human subjects research (IRB# 38269). Reporting followed STROBE guidelines. Additional methods appear in eMethods in the Supplement.

Respondents reported lifetime use of AI chatbots or companions and use for emotional support. We classified respondents as never users (including 39 who were unsure), emotional support users, and other chatbot users (reported AI use, but not for emotional support). Chatbot users also reported whether advice had felt emotionally harmful.

Depressive symptoms were measured with the 8-item Patient Health Questionnaire (PHQ-8; scores ≥10),^5^ and anxiety symptoms by the 7-item Generalized Anxiety Disorder scale (GAD-7; scores ≥10).^6^ Other outcomes were frequency of feeling lonely (usually or always), past-year serious thoughts of suicide, and a composite of past-year suicidal thoughts, a plan, or an attempt.

We estimated weighted prevalence with Korn-Graubard 95% CIs. Population counts equal weighted percentages multiplied by the 2025 population estimate for ages 18 to 24 (31.9 million).^7^ Survey-weighted quasi-Poisson log-link models estimated prevalence ratios adjusted for sex, race and ethnicity, education, household poverty level, sexual orientation, and age group, with never users as the reference group. A sensitivity analysis additionally adjusted for past-year counseling or therapy. Counts are unweighted and percentages are weighted. Analyses used R version 4.5.0 and the survey package.

## Results

Overall, 700 respondents had classified chatbot use (Table 1), with 342 (46.6%; 95% CI, 41.9%-51.4%) reporting ever use of an AI chatbot or companion and 88 (8.8%; 95% CI, 6.5%-11.4%) using it for emotional support, an estimated 2.8 million young adults (95% CI, 2.1-3.6 million). Of 338 chatbot users who answered, 31 (7.6%; 95% CI, 4.7%-11.6%) reported having received advice that felt emotionally harmful, an estimated 1.1 million young adults (95% CI, 0.7-1.7 million).

**Table 1.** Characteristics of US Young Adults Aged 18 to 24 Years by AI Chatbot Use.

| Characteristic | Overall<br>(n = 700) | Never users<br>(n = 358) | Other users<br>(n = 254) | Emotional support users<br>(n = 88) |
|---|---|---|---|---|
| **Age, y** |  |  |  |  |
| 18-19 | 196 (30) | 103 (31) | 72 (33) | 21 (17) |
| 20-24 | 504 (70) | 255 (69) | 182 (67) | 67 (83) |
| **Sex** |  |  |  |  |
| Male | 373 (52) | 198 (55) | 132 (51) | 43 (40) |
| Female | 327 (48) | 160 (45) | 122 (49) | 45 (60) |
| **Race and ethnicity** |  |  |  |  |
| American Indian or Alaska Native alone | 11 (2) | 7 (NA) | 4 (1) | 0 (0) |
| Asian alone | 42 (7) | 21 (8) | 12 (NA) | 9 (NA) |
| Black alone | 92 (16) | 48 (15) | 28 (16) | 16 (19) |
| Hispanic or Latino alone | 83 (11) | 51 (12) | 21 (6) | 11 (NA) |
| Middle Eastern alone | 1 (<1) | 0 (0) | 0 (0) | 1 (<1) |
| Multiracial and/or multiethnic | 80 (11) | 39 (8) | 34 (16) | 7 (NA) |
| Native Hawaiian or Pacific Islander alone | 4 (<1) | 2 (<1) | 1 (<1) | 1 (<1) |
| White alone | 377 (52) | 184 (52) | 151 (55) | 42 (45) |
| Not reported | 10 (1) | 6 (2) | 3 (<1) | 1 (NA) |
| **Education** |  |  |  |  |
| High school or less | 361 (53) | 218 (62) | 99 (43) | 44 (42) |
| Some college | 236 (35) | 102 (28) | 106 (43) | 28 (39) |
| Bachelor's degree or higher | 103 (12) | 38 (10) | 49 (15) | 16 (19) |
| **Household income, % of federal poverty level** |  |  |  |  |
| <100 | 129 (15) | 88 (20) | 28 (7) | 13 (NA) |
| 100 to <200 | 125 (23) | 62 (22) | 41 (22) | 22 (NA) |
| 200 to <400 | 212 (25) | 109 (26) | 74 (23) | 29 (28) |
| 400 or higher | 234 (37) | 99 (32) | 111 (48) | 24 (26) |
| **Sexual orientation** |  |  |  |  |
| Straight | 481 (74) | 244 (73) | 184 (76) | 53 (68) |
| Gay, lesbian, bisexual, or other | 127 (13) | 70 (13) | 38 (13) | 19 (NA) |
| Not reported | 92 (14) | 44 (14) | 32 (12) | 16 (19) |
| **Metropolitan status (rurality)** |  |  |  |  |
| Metropolitan | 613 (86) | 305 (83) | 228 (91) | 80 (89) |
| Nonmetropolitan | 87 (14) | 53 (17) | 26 (9) | 8 (NA) |

Values are unweighted No. (survey-weighted %). Six respondents with missing chatbot responses are excluded. Never users include 39 who were unsure. Percentages use column totals and are rounded to whole numbers; totals may differ from 100%. Nonzero percentages below 1% appear as <1. NA indicates suppression under NCHS reliability criteria. Zero percentages indicate no sampled respondents in that category. Race and ethnicity categories are mutually exclusive. Categories follow the NCHS public-use file; missing responses appear as Not reported. Regression models retained four race and ethnicity categories: White alone, Black alone, Hispanic or Latino alone, and all remaining responses. Education includes imputed values that were imputed by NCHS. Rurality uses the 2023 NCHS county classification: nonmetropolitan includes micropolitan and noncore counties; metropolitan includes all four metropolitan categories. Among emotional support users, the metropolitan percentage is shown although its nonmetropolitan complement does not meet reliability criteria.

Compared with never users, emotional support users had higher prevalence of depressive symptoms (adjusted prevalence ratio [APR], 1.92; 95% CI, 1.01-3.67), anxiety symptoms (APR, 2.32; 95% CI, 1.24-4.31), and frequent loneliness (APR, 2.41; 95% CI, 1.41-4.11) (Figure). For suicidal thoughts alone, the APR was 1.78 (95% CI, 0.83-3.80). For suicidal thoughts, a plan, or an attempt, the APR was 2.20 (95% CI, 1.03-4.71). Additional adjustment for past-year counseling or therapy yielded APRs of 1.63 (95% CI, 0.88-3.02) for depressive symptoms, 2.17 (95% CI, 1.17-4.00) for anxiety symptoms, 2.24 (95% CI, 1.26-3.99) for loneliness, and 1.80 (95% CI, 0.80-4.05) for suicidal thoughts, a plan, or an attempt.

## Discussion

Lifetime chatbot use was lower than the 88.8% reported in a 2026 nonprobability panel of 1,500 adults ages 18-24.^3^ Differences in recruitment, survey weighting, timing, and question wording may contribute to the discrepancy. In primary models, emotional support users were approximately twice as likely as never users to report depressive symptoms, anxiety symptoms, frequent loneliness, and past-year suicidal thoughts or behaviors. After adjustment for past-year counseling or therapy, estimates attenuated for all outcomes, but anxiety and loneliness confidence intervals continued to exclude one. Young adults with greater mental health needs may seek both counseling and chatbot support, which could partially explain the attenuation, but the cross-sectional nature of the data cannot establish this. Reports of emotionally harmful advice align with vignette and benchmark studies documenting inappropriate responses to mental health queries.^8^ A preprint using the same survey examined harmful feedback and perceptions of AI among adult chatbot users.^9^ We examined whether young adult emotional support users had higher prevalence of mental health concerns than never users. The survey measured lifetime chatbot use, while symptoms were relatively current.

NCHS collected mental health outcomes for benchmarking and cautions against national prevalence estimates of these mental health outcomes.^4^ Our group comparisons remain subject to selection bias and residual confounding. An estimated 2.8 million US young adults have used an AI chatbot for emotional support. Longitudinal studies using consistent exposure measures are needed to establish whether symptoms precede or follow chatbot use.

## Statements

### Ethics

Johns Hopkins Bloomberg School of Public Health determined that this analysis of deidentified public data was not human subjects research (IRB# 38269).

### Data Availability

The Round 8 public-use data file and its documentation are available from the National Center for Health Statistics (https://www.cdc.gov/nchs/rapid-surveys/documentation/round-8.html). The analysis code is available from the corresponding author on request.

### Use of Artificial Intelligence

We used Claude Fable 5.2 (Anthropic) and Codex (GPT-6; OpenAI) to assist with developing R code and drafting and revising manuscript text. Dr Haroz directed the analysis and interpretation. All authors reviewed and revised the manuscript and take responsibility for the accuracy and integrity of its content, including AI-assisted content.

## Figure

**Figure.**
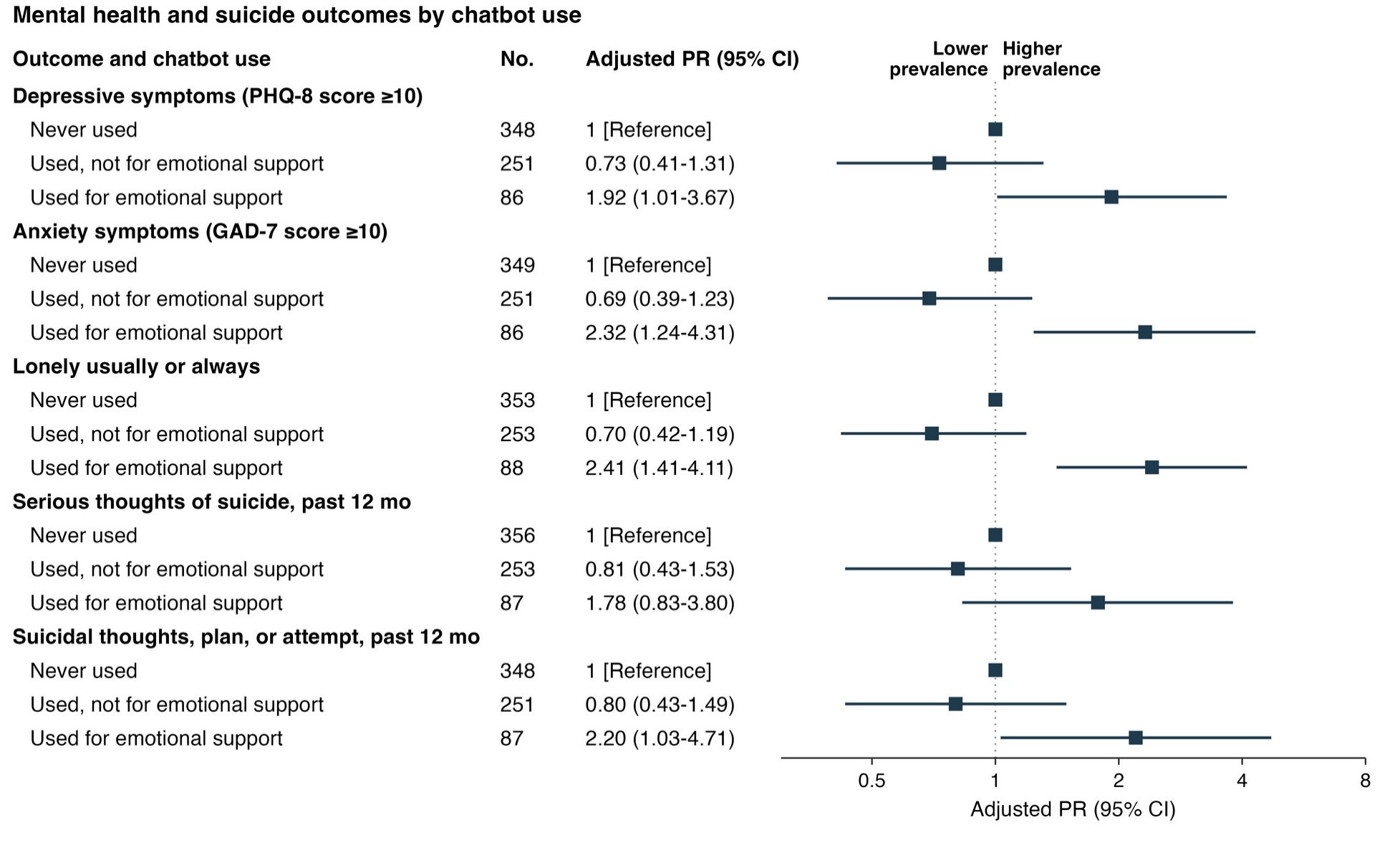
Mental Health and Suicide Outcomes by AI Chatbot Use Among US Adults Ages 18 to 24 Prevalence ratios (PRs) are from survey-weighted log-link regression models, one for each outcome, adjusted for sex, race and ethnicity, education, household poverty level, sexual orientation, and age group. The reference group is respondents who had never used an AI chatbot or companion. No. is the unweighted number of respondents in each group. Error bars are 95% CIs. PHQ-8 indicates 8-item Patient Health Questionnaire; GAD-7, 7-item Generalized Anxiety Disorder scale.

## References

1. Gottfried J, Bishop W, Anderson M, Faverio M, Park E, McClain C. How opinions and use of AI differ by age. Pew Research Center. June 17, 2026. Accessed December 3, 2026. https://www.pewresearch.org/internet/2026/06/17/how-opinions-and-use-of-ai-differ-by-age/

2. McBain RK, Bozick R, Diliberti M, et al. Use of generative AI for mental health advice among US adolescents and young adults. JAMA Netw Open. 2025;8(11):e2542281. doi:10.1001/jamanetworkopen.2025.42281

3. Russell AM, Bergman BG, Donaldson SI, Allem JP. Generative AI chatbot use for mental health support, symptoms, and help-seeking in young adults. JAMA Netw Open. 2026;9(11):e2647599. doi:10.1001/jamanetworkopen.2026.47599

4. National Center for Health Statistics. Rapid Surveys System Round 8 survey description. Last revised July 21, 2026. Accessed December 3, 2026. https://www.cdc.gov/nchs/data/rss/round8/RSS8-SurveyDescription.pdf

5. Kroenke K, Strine TW, Spitzer RL, Williams JBW, Berry JT, Mokdad AH. The PHQ-8 as a measure of current depression in the general population. J Affect Disord. 2009;114(1-3):163–173. doi:10.1016/j.jad.2008.06.026

6. Spitzer RL, Kroenke K, Williams JBW, Löwe B. A brief measure for assessing generalized anxiety disorder: the GAD-7. Arch Intern Med. 2006;166(10):1092–1097. doi:10.1001/archinte.166.10.1092

7. Annie E. Casey Foundation KIDS COUNT Data Center. Adult population by age group in United States. Updated July 2026. Accessed December 6, 2026. https://datacenter.aecf.org/data/tables/6538-adult-population-by-age-group

8. Diel A, Torous J, Cuijpers P, et al. A scoping review on the mental health harms of LLM-based chatbots. NPJ Digit Med. 2026;9(1):644. doi:10.1038/s41746-026-03054-x

9. Andrew C. Turning to Artificial Intelligence for Emotional Support: A Blessing or a Public Health Concern? Evidence From the 2026 NCHS Rapid Surveys System. Research Square. Preprint posted December 8, 2026. doi:10.21203/rs.3.rs-11988074/v1

