## Supplement 1. Additional Methods for "AI Chatbot Use for Emotional Support and Mental Health Symptoms Among US Young Adults"

### eMethods. Additional Survey and Analytic Methods

#### Survey design and demographic measures

We analyzed Round 8 of the National Center for Health Statistics (NCHS) Rapid Surveys System using the public-use file and survey documentation. The survey combined respondents from the AmeriSpeak and KnowledgePanel probability panels. The reported completion rate describes participation among panel members invited to Round 8 and does not incorporate earlier panel recruitment or retention.^1^

We retained the NCHS public-use race and ethnicity categories in Table 1. For regression, we grouped race and ethnicity as White alone, Black alone, Hispanic or Latino alone, and all remaining categories, including missing responses.

#### Missing responses and outcome coding

We excluded respondents whose chatbot use could not be classified. Respondents unsure whether they had ever used a chatbot were included with never users. Each outcome model excluded respondents missing that outcome. For the suicide composite, any reported past-year suicidal thought, plan, or attempt counted as positive. We classified the composite as negative only when all three responses were negative.

The counseling-adjusted models excluded respondents missing past-year counseling or therapy. Missing sexual orientation responses formed a separate category. We retained the education values imputed by NCHS and performed no additional imputation.

#### Survey estimation

We used the combined-panel weights, strata, and primary sampling units supplied by NCHS. We created the survey design using all respondents and then restricted the design to the eligible age and response groups.

Separate survey-weighted quasi-Poisson regression models with a log link estimated adjusted prevalence ratios for each binary outcome. Never users were the reference group. Covariates were categorical and included sex, race and ethnicity, education, household poverty level, sexual orientation, and age group (18–19 or 20–24 years). We fit an outcome model only when the emotional-support group contained at least 10 respondents with and 10 without the outcome. We used design-based standard errors and Wald 95% confidence intervals. Analyses used R version 4.5.0 and survey version 4.5.

We used Korn-Graubard 95% confidence intervals for proportions and NCHS criteria to assess the reliability of percentages.^2^ Table 1 retains all counts and shows observed zero percentages when they meet these criteria.

For population counts, we treated the external population total as fixed. The estimate for emotionally harmful advice uses a weighted proportion among all respondents with classifiable use and a valid harm classification. Never users were classified as not having received harmful chatbot advice. Chatbot users missing the harm response were excluded. The percentage reporting harmful advice in the Results uses chatbot users who answered that item as its denominator.

#### Ethics and reporting

The Johns Hopkins Bloomberg School of Public Health Institutional Review Board determined that this analysis was Research/Not Human Subjects Research (IRB# 38269). Reporting followed the Strengthening the Reporting of Observational Studies in Epidemiology (STROBE) guidelines.

#### References

1. National Center for Health Statistics. Rapid Surveys System Round 8 survey description. Last revised July 21, 2026. Accessed December 3, 2026. https://www.cdc.gov/nchs/data/rss/round8/RSS8-SurveyDescription.pdf

2. Parker JD, Talih M, Malec DJ, et al. National Center for Health Statistics data presentation standards for proportions. National Center for Health Statistics; 2017. Series 2, No. 175. https://www.cdc.gov/nchs/media/pdfs/2024/09/sr02_175.pdf
